# Toward single-assay genomic profiling for combined breast cancer risk stratification

**DOI:** 10.64898/2026.12.29.26371426

**Authors:** Kevin Nathanael Ramanto, Audrey Qi Hui Ng, Malini Sundar, Siao Ting Chong, Bijak Rabbani, Rayhan Maheswara Pramanda, Maureen Gembryani Mulia, Laurensia Danis Anggradita, Pamela Hui Peng Gan, Arun George Devasia, Alvin Wei Tian Ng, Mar Gonzalez-Porta, Levana Sani, Joanne Ngeow

## Abstract

Breast cancer risk models that combine clinical factors, polygenic risk scores (PRS), and monogenic pathogenic/likely pathogenic (P/LP) variants require sequencing workflows that capture both common genome-wide variation and rare high-penetrance variants. We compared low-coverage whole-genome sequencing (lcWGS), blended genome-exome sequencing (BGE), and targeted adaptive sampling long-read sequencing (TAS-LRS) for combined genetic risk assessment. PRS performance was assessed using PRS-site callability, genotype dosage concordance, and PRS z-score agreement based on the Mavaddat 313-SNP breast cancer PRS, together with concordance of categorical risk classification. Monogenic performance was assessed as sensitivity for known P/LP variants in *BRCA1*, *BRCA2*, and *PALB2*. A combined risk model was then applied to UK Biobank (UKB) European-ancestry and Asian-ancestry population-based samples and to a Singapore clinical cohort from the National Cancer Centre Singapore (NCCS) to assess cohort-level stratification signals across populations. Mean PRS-site callability was high across platforms (96.49-99.32%) and categorical PRS-based classifications were fully concordant (κ=1.0) despite modest differences in PRS z-scores. TAS-LRS and BGE detected all known P/LP variants in available samples (7/7 and 6/6 respectively), including variants missed by lcWGS at standard low-pass depth. Across three case-control cohorts, the combined model showed higher sensitivity than any individual risk component, with positive net reclassification improvement estimates in each cohort. Cross-population analyses spanning European-ancestry, Asian-ancestry, and Singaporean clinical populations provided preliminary support for the applicability of the combined workflow across diverse populations. In this pilot evaluation, TAS-LRS and BGE produced PRS-based classifications concordant with lcWGS while enabling detection of high-penetrance pathogenic variants, supporting further evaluation as single-workflow approaches for combined breast cancer genetic risk assessment. Larger studies are warranted to characterize boundary-case discordance rates and platform-specific biases.

**What’s New?:** We compared three sequencing workflows for combined breast cancer risk assessment. Blended genome–exome (BGE) and targeted adaptive sampling long-read sequencing (TAS-LRS) produced polygenic risk classifications concordant with low-coverage whole-genome sequencing (lcWGS) and additionally detected pathogenic *BRCA1*, *BRCA2*, and *PALB2* variants missed at standard low-pass depth. A combined clinical, polygenic, and monogenic model improved sensitivity across European and Asian cohorts, supporting further evaluation of single-assay genomic profiling.

## 1. INTRODUCTION

Breast cancer is a multifactorial condition with a substantial genetic component.^1^ Early diagnosis and intervention are crucial; however, population-wide screening can be costly. Risk stratification tools can help improve screening programs by identifying individuals at higher risk who may benefit from earlier or more frequent screening interventions. Early tools such as the Gail model (Breast Cancer Risk Assessment Tool) estimate breast cancer risk based on lifestyle and environmental factors.^2^ In the 1990s, the *BRCA1* and *BRCA2* were found to be associated with a significantly increased risk of breast cancer.^3, 4^ Since then, additional highly penetrant breast cancer-associated genes have been identified and screening for loss-of-function (LoF) variants in these is now part of routine clinical practice.^5^ Genome-wide association studies (GWAS) have identified numerous common variants with small effect sizes that can be used to predict lifetime breast cancer risk through polygenic risk scores (PRS), with predictive power comparable to that of models based on the other two types of risk.^6^ Recent studies have shown that integrating monogenic, polygenic, and clinical information further improves risk stratification, as implemented for example in the Breast and Ovarian Analysis of Disease Incidence Estimation Algorithm (BOADICEA).^7^

To implement these combined risk models, genotyping methods need to capture both rare high-penetrance variants and common low-effect variants. Cheaper, targeted methods such as microarrays can efficiently genotype common PRS sites, but they are limited to pre-specified variant sets and are less able to capture novel or population-specific pathogenic variants in high-penetrance genes. Extending array coverage to include such variants requires custom panel design or regular updates to reflect emerging variant discoveries, increasing cost and complexity. Targeted sequencing such as whole-exome sequencing (WES) can detect novel or low-frequency coding variants, but it does not capture many non-coding sites that contribute to PRS models. Whole-genome sequencing (WGS) can capture both classes of variation but remains costly for population-scale risk assessment. Lower-cost alternatives have therefore been developed. Low-coverage whole-genome sequencing (lcWGS) can yield imputed genotypes that are highly concordant with array genotyping for common variants, but performance declines for lower-frequency or poorly represented SNPs. Blended genome and exome sequencing (BGE) combines deep WES with low-pass short-read WGS, aiming to close this gap.^8^ Targeted adaptive sampling long-read sequencing (TAS-LRS) provides high coverage of clinically relevant loci, with potential advantages for phasing and structural variant detection, while retaining genome-wide coverage sufficient for imputation-based PRS.^9^ However, the comparative performance of these emerging workflows against established lcWGS, and their suitability as single sequencing methods for combined monogenic and polygenic risk reporting, has not been systematically evaluated.

In this study, we evaluate three sequencing platforms, lcWGS, BGE, and TAS-LRS, for their ability to support the genetic components of a combined breast cancer risk model encompassing monogenic, polygenic, and clinical risk. In a pilot platform comparison, we assess whether TAS-LRS and BGE can generate PRS-based risk classifications comparable to lcWGS while additionally enabling detection of pathogenic variants in high-penetrance genes, supporting their potential feasibility as single-workflow alternatives to current multi-assay approaches. To contextualize the clinical relevance of this framework, we further examine whether the combined risk model produces expected stratification signals in European and Asian cohorts, including a Singaporean clinical cohort, providing preliminary support for its applicability in Asian populations.

## 2. METHODS

### 2.1 Ethics approval and consent to participate

Patients were recruited from the Cancer Genetics Service at the National Cancer Centre Singapore (NCCS). Genetic variants had been identified prior to and independently of this study through clinical genetic testing performed by laboratories accredited by the College of American Pathologists (CAP) and certified under the Clinical Laboratory Improvement Amendments (CLIA). All participants provided written informed consent, and the study received approval from the SingHealth Centralized Institutional Review Board (CIRB), ECOS Ref: 2018-2456.

### 2.2 Sample selection

The study design and the samples selected for each analysis are shown in Figures **S1** and **S2**.

#### 2.2.1 NCCS cohort

Patients were recruited from the NCCS. Genomic DNA was extracted from patient whole blood using the Blood & Cell Culture DNA Midi Kit (Qiagen, Cat #13343) according to the manufacturer’s instructions. Of 250 collected blood samples, two were excluded due to failed quality control, and controls with a family history of breast cancer were excluded, yielding 194 samples (Figure **S2b**). The remaining NCCS cohort participants were classified into three groups: (1) carriers, comprising 12 breast cancer patients with pathogenic or likely pathogenic (P/LP) *BRCA1* variants, 19 with P/LP *BRCA2* variants, and 4 with P/LP *PALB2* variants; (2) 88 non-carriers (breast cancer patients without P/LP variants in these three genes); and (3) 71 controls (individuals without breast cancer and without P/LP variants in these genes).

#### 2.2.2 Sequencing platform comparison samples

Nine NCCS samples were selected to benchmark platforms across high-penetrance P/LP variants in *BRCA1*, *BRCA2*, and *PALB2* and across variant types (single-nucleotide variants and indels). Eight samples were genotyped using BGE, TAS-LRS, and lcWGS, while one sample was genotyped using TAS-LRS and lcWGS only. In addition, the reference sample HG005 (Genome in a Bottle (GIAB) Consortium) was sequenced in triplicate on the TAS-LRS and lcWGS to benchmark imputation accuracy against an orthogonal high-confidence truth set (accession EGAD50000001609). HG005 was not sequenced through the BGE pipeline and was excluded from BGE-related benchmarking.

#### 2.2.3 UK Biobank (UKB) samples

The UKB resource includes genetic and health data from 501,935 individuals in the United Kingdom. Our cohort was restricted to 230,349 European and Asian female participants (application number 82910). Cases were individuals with a breast cancer diagnosis defined by ICD-10 code C50 (malignant neoplasm of breast). Controls were individuals with no personal or family history of breast cancer and no personal history of breast biopsies (Figure **S2a**).

### 2.3 Sequencing platforms

#### 2.3.1 Low-coverage Whole-Genome Sequencing (lcWGS)

Genomic DNA from the NCCS clinical samples was sequenced using an lcWGS strategy on the MGI DNBSEQ-G400 platform. Libraries were prepared using MGIEasy FS DNA Library Prep Set and circularized on the MGI SP-100 instrument. Sequencing was performed with PE150 chemistry and generated a mean of 57.25 million reads per sample with a mean Q30 score of 92.28% and mean depth of 5.51×. See **Supplementary Methods** for complete library preparation and QC protocol.

#### 2.3.2 Blended Genome-Exome Sequencing (BGE)

WGS libraries were constructed with the Twist Library Preparation EF Kit 2.0, and WES enrichment used the Twist Alliance Clinical Research Exome panel. Sequencing was conducted on the MGI DNBSEQ-G400 platform, with a mean off-target WGS depth of 14.56× and a mean on-target WES depth of 791.36× (**Supplementary Methods**)

#### 2.3.3 Targeted Adaptive Sampling Long-Read Sequencing (TAS-LRS)

Long-read targeted sequencing was performed using the Oxford Nanopore Technologies (ONT) PromethION P2 Solo platform with adaptive sampling enabled. As previously described,^10^ each library was barcoded and sequenced in two stages: 1 hour of WGS, followed by a 72-hour stage with adaptive sampling. A wash-and-reload strategy was employed to maximize sequencing output. MinKNOW version 24.02.16 (one run) and 24.11.10 (two subsequent runs) were used. See **Supplementary Methods** for shearing, barcoding, and flow cell loading steps. Mean off-target and on-target depths were 1.68× and 20.73×, respectively.

### 2.4 Variant calling and imputation

Workflow for variant calling and imputation is described in Figure **S3**.

#### 2.4.1 Mapping and variant calling for lcWGS and BGE

The raw sequencing data generated from the lcWGS and BGE were mapped to GRCh38 reference genome with DRAGMAP (v1.3.0) (https://github.com/Illumina/DRAGMAP). Variant calling for both platforms was performed with GATK-DRAGEN (v4.2.6.1)^11^. P/LP variants were identified through standard variant calling, and force genotyping was additionally applied in the same run to report genotypes at all PRS sites. Imputation of lcWGS data was performed using GLIMPSE2^12, 13^ with a binary reference panel constructed from the 1000 Genomes Project (1KGP) Phase 3 dataset using GLIMPSE2_chunk and GLIMPSE2_split_reference. Variant calls and imputed genotypes were combined into a single VCF per sample according to the following criteria: (1) variants were retained if they had FILTER = PASS (called) or an imputation INFO score > 0.8 (imputed); and (2) at sites with conflicting genotypes between variant calling and imputation, the imputed genotype was prioritized given the higher uncertainty of variant calls at low depth. Sites not meeting these criteria were treated as missing.

#### 2.4.2 Mapping and variant calling for TAS-LRS

Mapping for TAS-LRS samples was carried out as described in Gan et al.^10^ Briefly, nanopore reads were aligned to the GRCh38 reference genome using minimap2 (v2.22; preset: -ax map-ont).^14, 15^ Variant calling at high-penetrance gene loci was performed using Clair3 (v1.0.5).^16^ For PRS derivation, off-target reads were extracted from the aligned BAM and imputed using GLIMPSE2 with the 1KGP Phase 3 reference panel as previously described in Gan et al.^10^

### 2.5 Risk score calculation

#### 2.5.1 Clinical risk score

Clinical risk was calculated for both UKB and NCCS cohorts using the Gail model calibrated to Singaporean demographic data.^17^ For UKB, the following data fields were extracted using the Table Exporter: age at recruitment (Data-Field 21022), race (Data-Field 21000), age at menarche (Data-Field 2714), age at first live birth (Data-Field 2754), illnesses of mother (Data-Field 20110), illnesses of siblings (Data-Field 20111), and operation code (Data-Field 20004). Equivalent clinical risk factors were collected from NCCS participants by survey. These variables were used to estimate each individual’s 5-year absolute risk of breast cancer based on non-genetic risk factors.

#### 2.5.2 Polygenic risk score (PRS)

PRS values were calculated using genotype data from UKB DRAGEN for WGS (BGEN format) and from NCCS lcWGS. Scores were derived using the 313 variants of breast cancer PRS published by Mavaddat et al.,^6^ implemented through PLINK (version 2). Variants were harmonized to the published effect-allele specification by matching genomic position and allele representation on GRCh38. The weighted sum of 313 variants included in the model was calculated, with missing values imputed using the --read-freq option and gnomAD v3.1.2 allele frequencies. Z-scores were calculated from PLINK based on the Multiethnic Cohort (MEC) Southeast Asian reference and ancestry-adjusted using the first four principal components derived from the 1KGP dataset as described in Hao et al.^18^ Absolute risk was reported based on the calibration from the MEC data from Liu et al.^17^

#### 2.5.3 Monogenic risk

For the NCCS cohort, P/LP status in *BRCA1*, *BRCA2*, and *PALB2* was determined from prior clinical genetic testing, with variants classified according to the American College of Medical Genetics and Genomics (ACMG) and Association for Molecular Pathology (AMP) guidelines into one of five categories: pathogenic, likely pathogenic, variant of uncertain significance (VUS), likely benign, or benign. For UKB, P/LP status in the same three genes (*BRCA1*, *BRCA2*, and *PALB2*) was determined by annotating variants against ClinVar, restricting to those with minimum review status of two stars. This approach was required as UKB participants lacked pre-existing clinical variant classifications, unlike the NCCS cohort where P/LP status was already established through diagnostic testing.

#### 2.5.4 Combined risk stratification

Individuals were categorized as elevated risk if their 5-year absolute clinical or polygenic risk exceeded 1.7%, approximating the 1.66% threshold used to define high-risk women eligible for breast cancer risk-reducing interventions,^19, 20^ and/or if their pathogenic variant was identified in a high-penetrance risk gene (*BRCA1/2* or *PALB2*). Individuals meeting neither criterion were categorized as average risk.

### 2.6 Platform comparison

#### 2.6.1 PRS loci evaluation

Callability was calculated as the proportion of the 313 Mavaddat PRS sites with passing genotype calls. Genotype concordance was assessed at both the per-site and per-sample level using custom Python scripts, restricted to the eight samples with complete data across all three platforms. Per-sample concordance was calculated as the proportion of sites with identical dosage across three platforms out of all callable sites. Per-site concordance was restricted to the 296 sites where all samples had calls across all three platforms. At these sites, concordance was calculated as the proportion of samples showing identical dosage calls across all three platforms. Imputation accuracy was additionally benchmarked against HG005 using an orthogonal truth set. Imputed genotype dosages at the 279 PRS loci imputable from the 1KGP Phase 3 reference panel were compared against the GIAB high-confidence variant calls. Per-replicate dosage R² and non-reference genotype concordance were calculated against the truth set, and within-platform reproducibility was assessed by pairwise R² between replicates.

#### 2.6.2 PRS score concordance

Agreement between PRS scores across the three platforms (n = 8 for comparison involving BGE; n = 9 for TAS-LRS vs. lcWGS comparisons) was assessed using the Bland-Altman analysis, with 95% limits of agreement (LoA) defined as mean bias ± 1.96 standard deviations. Standard deviation was calculated as the sample standard deviation (n - 1 degrees of freedom).

#### 2.6.3 PRS risk category concordance

To compare the combined risk model across sequencing platforms (lcWGS, BGE, and TAS-LRS), Cohen’s kappa (κ) statistic was calculated in a pairwise manner between the three platforms (n = 8 for comparison involving BGE; n = 9 for TAS-LRS vs. lcWGS comparisons). This was done to quantify the reliability of the clinical risk categorizations (i.e., “AVERAGE” vs. “ELEVATED”) while adjusting for the probability of agreement occurring by chance using the formula:

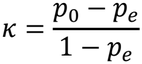

where p_0_ represents the observed proportional agreement between two platforms and p_e_ represents the hypothetical probability of chance agreement based on the marginal frequencies of each risk category. All statistical analyses for concordance were performed using custom python scripts.

#### 2.6.4 P/LP detection concordance in *BRCA1/2*, and *PALB2*

P/LP variant calls generated from each sequencing platform (BGE, TAS-LRS, and lcWGS) were compared against the original clinical genetic testing results for each NCCS sample to assess concordance. A call was considered concordant if the platform detected the same P/LP variant with a matching genotype as identified through prior clinical testing. This comparison was restricted to the nine samples in the platform comparison cohort, with BGE-specific concordance assessed in the eight samples for which BGE data were available.

### 2.7 Statistical analysis

#### 2.7.1 AUC calculation

Area under the receiver operating characteristic curve (AUC) for combined risk was calculated as in Rabbani et al.^21^ In brief, a set of possible thresholds was applied to both the clinical and polygenic scores to infer a categorical combined risk, while also incorporating the presence of a monogenic variant. From this, sensitivity and specificity at each threshold were calculated, and ROC curves were constructed based on these values. AUC was not calculated for monogenic risk due to its binary carrier/non-carrier classification.

#### 2.7.2 Net Reclassification Improvement (NRI)

NRI was calculated for the combined model relative to clinical risk alone and monogenic risk alone, quantifying the net proportion of cases correctly reclassified as elevated and controls correctly reclassified as average by the addition of further risk components:

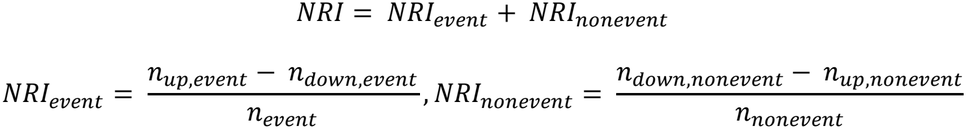

where “up” and “down” denote reclassification to a higher or lower risk category (average vs. elevated) by the combined model relative to the comparator risk model. NRI confidence intervals and p-values were calculated using standard error propagation from the event and non-event NRI components.

## 3. RESULTS

### 3.1 Platform comparison cohorts and sequencing summary

We evaluated three sequencing platforms for the assessment of polygenic risk scores (PRS) and monogenic P/LP variants in a single workflow: short-read BGE, TAS-LRS, and lcWGS. Nine samples (seven cases and two controls) underwent both lcWGS and TAS-LRS, of which eight (six cases and two controls) were additionally sequenced using BGE, due to the 8-plex run design. Sequencing metrics, including on-target depth, off-target depth, TAS-LRS read length N50, and total yield are summarized in Table **S1**. The mean depth across targeted gene regions was 5.51× for lcWGS, 20.73× for TAS-LRS, and 791.36× for BGE. These differences reflect the distinct sequencing approaches and coverage profiles of the three platforms. Mean off-target depth was 1.68× for TAS-LRS and 14.56× for BGE. Mean TAS-LRS read-length N50 was 11,482 bp. Mean total yield was 6.01 Gb for TAS-LRS, 73.77 Gb for BGE, and 17.32 Gb for lcWGS. Despite differences in sequencing coverage, all three platforms generated data for downstream PRS estimation, enabling comparisons of ancestry-adjusted PRS, percentile rankings, and 5-year absolute risk estimates (Table **1**).

**Table 1.** Concordance of PRS-derived breast cancer risk across sequencing platforms. Comparison of ancestry-adjusted polygenic risk scores (PRS), percentile groups, 5-year absolute risk estimates, and PRS-derived risk categories for nine samples sequenced using lcWGS, TAS-LRS, and BGE platforms. All three platforms showed concordant risk categorization for samples with available data. Sample D00177 was consistently classified as Elevated (95th–99th percentile; 5-year absolute risk of 1.87%), whereas all other samples were classified as Average.

| **Sample ID** | **lcWGS** |  |  |  | **TAS-LRS** |  |  |  | **BGE** |  |  |  |
|  | **Ancestry adjusted PRS** | **Percentile group** | **5-year absolute risk (%)** | **PRS-derived Risk Category** | **Ancestry adjusted PRS** | **Percentile group** | **5-year absolute risk (%)** | **Category** | **Ancestry adjusted PRS** | **Percentile group** | **5-year absolute risk (%)** | **Category** |
|---|---|---|---|---|---|---|---|---|---|---|---|---|
| D01494 | 0.57 | 40-60% | 0.82 | AVERAGE | 0.10 | 20-40% | 0.64 | AVERAGE | 0.72 | 40-60% | 0.82 | AVERAGE |
| D00081 | -0.19 | 20-40% | 0.64 | AVERAGE | -1.04 | 1-5% | 0.41 | AVERAGE | -0.32 | 10-20% | 0.56 | AVERAGE |
| D00177 | 2.61 | 95-99% | 1.87 | ELEVATED | 2.39 | 95-99% | 1.87 | ELEVATED | 2.27 | 95-99% | 1.87 | ELEVATED |
| D00766 | 0.35 | 40-60% | 0.82 | AVERAGE | 0.006 | 20-40% | 0.64 | AVERAGE | Not Available |  |  |  |
| D00772 | -0.16 | 20-40% | 0.64 | AVERAGE | -0.39 | 10-20% | 0.56 | AVERAGE | 0.35 | 40-60% | 0.82 | AVERAGE |
| D02025 | -0.01 | 20-40% | 0.51 | AVERAGE | -0.19 | 20-40% | 0.51 | AVERAGE | 0.006 | 20-40% | 0.51 | AVERAGE |
| D00624 | 0.85 | 60-80% | 0.41 | AVERAGE | 0.76 | 60-80% | 0.41 | AVERAGE | 0.81 | 60-80% | 0.41 | AVERAGE |
| D01115 | 1.78 | 90-95% | 1.42 | AVERAGE | 1.10 | 60-80% | 0.97 | AVERAGE | 1.58 | 80-90% | 1.16 | AVERAGE |
| D01597 | 0.86 | 60-80% | 1.07 | AVERAGE | 0.89 | 60-80% | 1.07 | AVERAGE | 0.96 | 60-80% | 1.07 | AVERAGE |

### 3.2 PRS locus coverage and genotype concordance across platforms

For the PRS loci, mean callability across samples genotyped on all three platforms (n = 8) was 96.49% for TAS-LRS, 99.32% for BGE, and 98.80% for lcWGS, indicating high site coverage across all platforms. Out of 313 PRS sites, 17 sites (5.4%) had at least one missing call in at least one platform. At the remaining 296 fully callable sites, mean per-site concordance was 98.06% and mean per-sample genotype concordance was 98.05% (range: 96.69%-99.67%), with no individual sample showing systematically elevated discordance. Pairwise concordance was highest between BGE and lcWGS (99.49%) and lower between TAS-LRS and BGE (98.31%) and between TAS-LRS and lcWGS (98.27%). Within individuals, BGE and lcWGS were the most similar pair in six of the eight samples, in line with their higher pairwise concordance. Of these 296 fully callable sites, 39 were discordant in at least one sample, totaling 46 discordant genotype calls. In 34 of these 46 calls, TAS-LRS differed from BGE and lcWGS, which agreed with each other. Discordant sites were predominantly SNVs, with no significant enrichment for indels (9/39 vs 37/257 at concordant sites; Fisher’s exact p = 0.16), although 7 of the 9 discordant indels were in homopolymer regions. TAS-LRS read depth was low at both concordant and discordant calls, with a median of 1 read for each. In 22 of the 34 TAS-LRS discordant calls, TAS-LRS called a homozygous genotype where BGE and lcWGS called a heterozygous one; in the remaining 12, TAS-LRS called a heterozygous genotype where BGE and lcWGS called a homozygous one. Of these 22 calls, 19 occurred at sites with three or fewer TAS-LRS reads, where low coverage increases the probability that one allele is not sampled.^22^ At the sample level, the two samples with the highest off-target coverage (1.9×: D00772 and 3.5×: D02025; Table **S1**) showed no TAS-LRS-specific discordance. Together, these observations suggest that limited off-target coverage may contribute to TAS-LRS discordance. To confirm that cross-platform concordance reflected genuine imputation accuracy rather than shared reference panel bias, we benchmarked TAS-LRS and lcWGS imputed genotypes at 279 imputable PRS loci against the GIAB HG005 high-confidence truth set (Tables **S2** and **S3**). Among the 279 imputable sites based on the 1KGP panel, genotype R² of the triplicate-averaged dosage was 0.9964 for lcWGS and 0.9878 for TAS-LRS, with concordance of the 123 non-HOMREF sites of 1.0000 and 0.9919, respectively. BGE accuracy was not directly benchmarked against the truth set; however, given its 99.49% genotype concordance with lcWGS and the confirmed accuracy of lcWGS at these loci, BGE genotyping accuracy at PRS loci can be inferred to be comparable.

### 3.3 PRS score concordance and PRS-derived risk categorization

To assess numerical agreement between platforms, we performed pairwise Bland-Altman analysis of ancestry-adjusted PRS z-scores across all samples with available data from each platform pair (n = 9 for lcWGS versus TAS-LRS and n = 8 for comparisons including BGE, as sample D00766 did not yield a BGE result due to the 8-plex design of the BGE runs). BGE and lcWGS showed the closest numerical agreement, with a negligible mean bias of 0.008 and narrow 95% LoA of [-0.498, 0.514], consistent with their shared short-read sequencing chemistry. TAS-LRS and lcWGS showed a modest systematic bias of -0.337 (95% LoA [-0.893, 0.219]), with TAS-LRS producing lower PRS z-scores than lcWGS in eight of the nine samples. The TAS-LRS versus BGE comparison showed a similar bias of -0.344 (95% LoA [-1.004, 0.316]). The lower PRS z-scores from TAS-LRS are in line with its lower imputation accuracy relative to lcWGS in the HG005 benchmark, where genotype R² was 0.9878 and 0.9964, respectively. To investigate potential sources of the systematic negative bias observed in TAS-LRS PRS z-scores, we examined whether per-sample off-target sequencing depth correlated with the magnitude of the PRS z-score difference relative to lcWGS across the eight samples with complete three-platform data. No significant correlation was observed (Pearson r = 0.31, p = 0.45, n = 8), although the small sample size limits the statistical power to detect a modest relationship.

To determine the consequence of the numerical differences, we examined concordance of the final “AVERAGE” or “ELEVATED” risk classifications derived from each platform. All three platforms produced perfectly concordant risk categories across all samples (Table **1**), with Cohen’s κ = 1.0 for all pairwise comparisons, indicating that platform choice did not affect clinical risk stratification in this pilot cohort. The widest LoA was observed for TAS-LRS vs BGE (95% LoA [-1.004, 0.316]). However, given the perfect categorical concordance observed empirically across all samples, this numerical difference was considered negligible for risk classification in this pilot study.

To assess the relevance of observed numerical differences, each sample’s 5-year absolute risk was compared against the 1.7% classification threshold across all platforms. Two samples fell within 0.5% of the boundary on at least one platform: D00177 (0.17% above threshold across all platforms, classified “ELEVATED”) and D01115, whose 5-year absolute risk ranged from 0.97% (TAS-LRS) to 1.42% (lcWGS) across platforms, placing it 0.28%–0.73% below the threshold and classified “AVERAGE” across all platforms. Notably, D01115 also showed the second-largest PRS z-score discordance between lcWGS and TAS-LRS (0.68 units), exceeded only by D00081 at 0.85 units, yet maintained consistent “AVERAGE” classification, demonstrating preliminary evidence of categorical robustness at the most numerically challenging sample in the cohort. The remaining seven samples were at least 0.63% from the threshold on all platforms. Together, these findings provide preliminary support for the categorical concordance of the three workflows in this pilot cohort; larger studies enriched for boundary-proximal samples will be required to evaluate discordance rates under real-world conditions.

### 3.4 Detection of pathogenic variants in high-penetrance genes

Nine samples were sequenced with TAS-LRS and lcWGS, and eight with BGE. D00766 was left out of the BGE run because of the 8-plex design (Table **2**). Seven samples carried known P/LP variants in high-penetrance breast cancer genes (*BRCA1/2* and *PALB2*). The other two, D00624 and D01115, were negative controls.

**Table 2.**
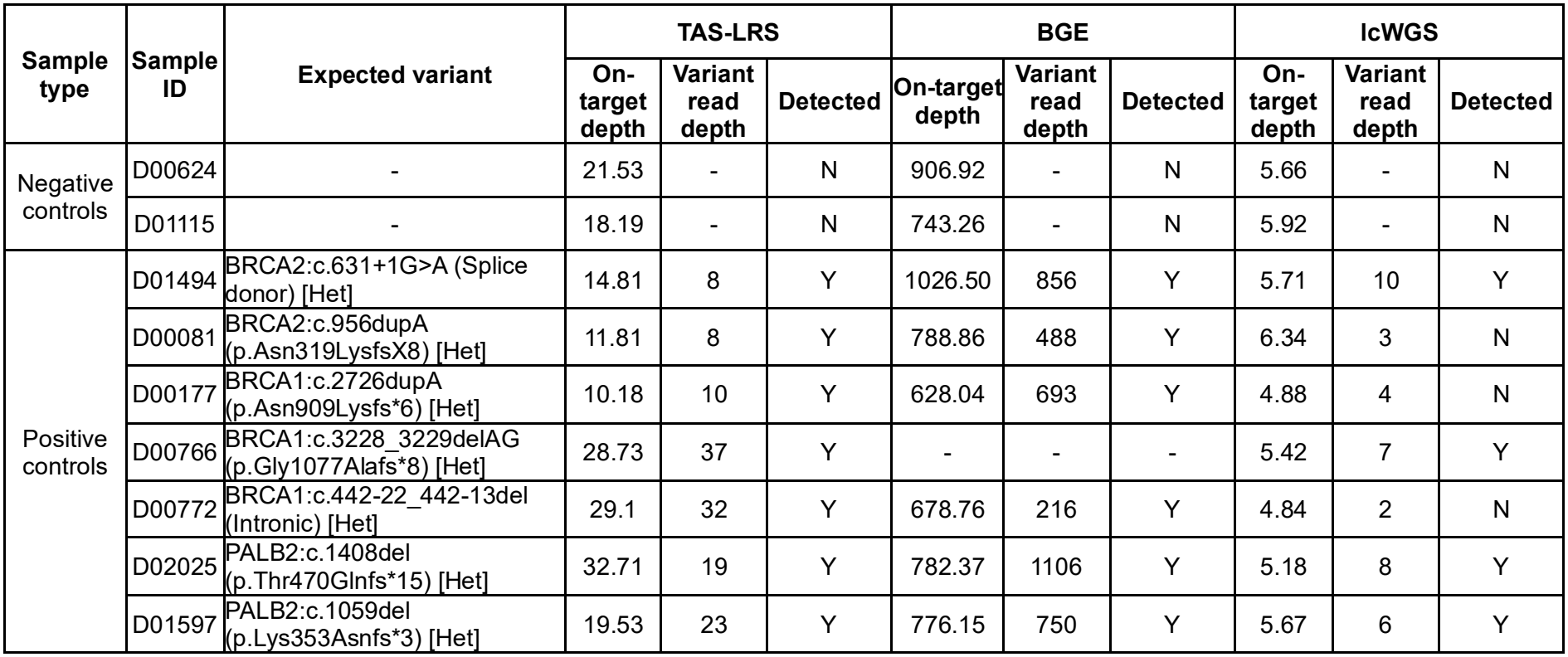
Detection of pathogenic variants in high-penetrance breast cancer susceptibility genes across sequencing platforms. Seven positive controls carrying pathogenic variants in *BRCA1*, *BRCA2*, or *PALB2*, and two negative controls were sequenced using TAS-LRS, BGE, and lcWGS platforms. All expected pathogenic variants were detected by TAS-LRS (n = 7) and BGE (n = 6), whereas lcWGS detected four of the seven, with no variants detected in the negative controls. Mean on-target sequencing depth ranged from 10.2–32.7× for TAS-LRS, 628–1,027× for BGE, and 4.8–6.3× for lcWGS.

TAS-LRS detected all seven P/LP variants, and BGE detected all six in the samples it sequenced. Both methods successfully detected *BRCA1*:c.442-22_442-13del, an intronic deletion, while lcWGS did not. At the mean on-target depth achieved in this study (5.51×), lcWGS detected four of seven variants. The three undetected variants were *BRCA2*:c.956dupA, *BRCA1*:c.2726dupA, and *BRCA1*:c.442-22_442-13del, consistent with the expected limitations of *direct variant calling* at low sequencing depth. lcWGS at standard low-pass depth is primarily intended for common variant imputation rather than rare variant detection, and these findings confirm that a dedicated higher-depth sequencing workflow is required for reliable monogenic risk reporting.

### 3.5 Risk model signal in cohorts

Having demonstrated that TAS-LRS and BGE produce risk classifications comparable to those of lcWGS based on PRS, and that both platforms show superior monogenic variant detection compared with lcWGS, we next applied combined risk model to larger cohorts to confirm that the workflow produces expected risk stratification signals in both European and Asian populations. These analyses therefore evaluate the risk model itself and should not be read as validation of TAS-LRS or BGE at scale. For the UKB cohorts, the combined model was applied to European and Asian case-control subsets (n = 225,372 and 4,977, respectively; Figure **S1**). For the NCCS cohort, monogenic variant status in *BRCA1/2* and *PALB2* was obtained from existing clinical sequencing data, and lcWGS was performed on the same individuals to enable polygenic risk scoring (n = 194). The combined risk for the NCCS cohort was therefore based on monogenic risk from targeted clinical sequencing, polygenic risk from lcWGS, and clinical risk factors from patient records.

In the UKB European cohort (n = 225,372), the combined risk model showed higher discrimination than clinical risk (Gail) or polygenic risk alone (AUC 0.68 [95% CI: 0.68–0.68] versus 0.63 [0.63–0.64] and 0.64 [0.64–0.65], respectively), with higher sensitivity at the predefined threshold (46.01% versus 36.18% and 14.37% respectively; Table **3**). A similar directional pattern was observed in the UKB Asian cohort (n = 4,977); sensitivity was also higher for the combined model (26.09% versus 7.91% for Gail and 19.76% for PRS). Discrimination was higher than clinical risk or PRS alone (AUC 0.68 [95% CI: 0.65–0.71] versus 0.64 [0.60–0.67] and 0.63 [0.59–0.67], respectively). The smaller sample size limits the precision of these estimates.

**Table 3.**
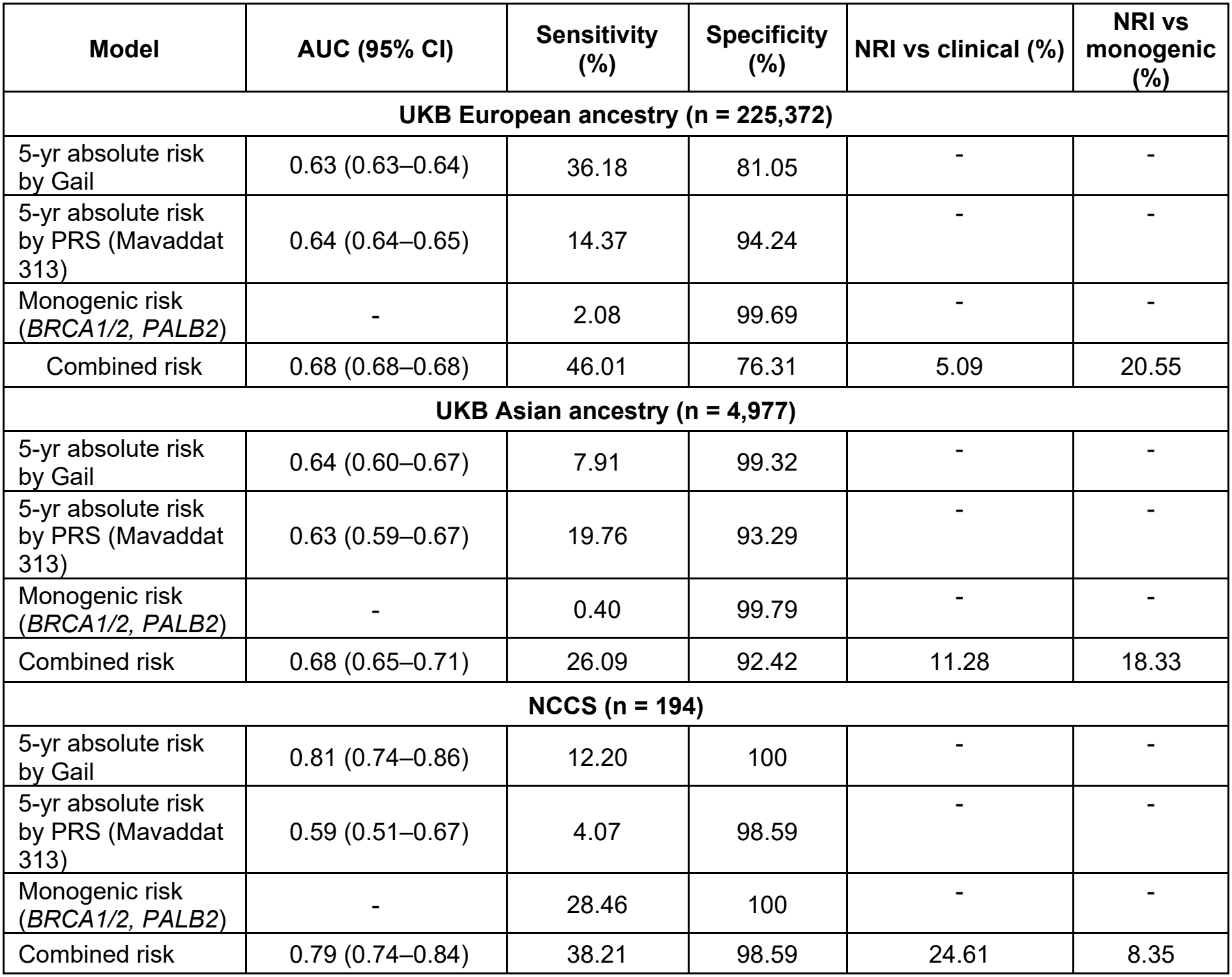
Performance of clinical, polygenic, monogenic, and combined breast cancer risk prediction models. Comparison of the area under the receiver operating characteristic curve (AUC; 95% confidence interval [CI]), sensitivity, specificity, and net reclassification improvement (NRI) across three cohorts: UK Biobank European-ancestry participants (n = 225,372), UK Biobank Asian-ancestry participants (n = 4,977), and NCCS participants (n = 194). The combined model demonstrated the highest sensitivity across all three cohorts (46.0%, 26.1%, and 38.2%, respectively) compared with the Gail model alone (36.2%, 7.9%, and 12.2%, respectively), although this was accompanied by lower specificity. The combined model also improved risk classification relative to the clinical model (NRI: 5.1%, 11.3%, and 24.6%) and the monogenic model (NRI: 20.6%, 18.3%, and 8.3%). In the NCCS cohort, the Gail model achieved the highest AUC (0.81), followed by the combined model (0.79).

| **Model** | **AUC (95% CI)** | **Sensitivity (%)** | **Specificity (%)** | **NRI vs clinical (%)** | **NRI vs monogenic (%)** |
|---|---|---|---|---|---|
| **UKB European ancestry (n = 225,372)** |  |  |  |  |  |
| 5-yr absolute risk by Gail | 0.63 (0.63–0.64) | 36.18 | 81.05 | - | - |
| 5-yr absolute risk by PRS (Mavaddat 313) | 0.64 (0.64–0.65) | 14.37 | 94.24 | - | - |
| Monogenic risk (*BRCA1/2, PALB2*) | - | 2.08 | 99.69 | - | - |
| Combined risk | 0.68 (0.68–0.68) | 46.01 | 76.31 | 5.09 | 20.55 |
| **UKB Asian ancestry (n = 4,977)** |  |  |  |  |  |
| 5-yr absolute risk by Gail | 0.64 (0.60–0.67) | 7.91 | 99.32 | - | - |
| 5-yr absolute risk by PRS (Mavaddat 313) | 0.63 (0.59–0.67) | 19.76 | 93.29 | - | - |
| Monogenic risk (*BRCA1/2, PALB2*) | - | 0.40 | 99.79 | - | - |
| Combined risk | 0.68 (0.65–0.71) | 26.09 | 92.42 | 11.28 | 18.33 |
| **NCCS (n = 194)** |  |  |  |  |  |
| 5-yr absolute risk by Gail | 0.81 (0.74–0.86) | 12.20 | 100 | - | - |
| 5-yr absolute risk by PRS (Mavaddat 313) | 0.59 (0.51–0.67) | 4.07 | 98.59 | - | - |
| Monogenic risk (*BRCA1/2, PALB2*) | - | 28.46 | 100 | - | - |
| Combined risk | 0.79 (0.74–0.84) | 38.21 | 98.59 | 24.61 | 8.35 |

In the NCCS cohort (n = 194), clinical risk showed the highest individual AUC (0.81 [95% CI: 0.74–0.86]), likely reflecting the nature of this cohort which is enriched for individuals with strong clinical risk profiles. The polygenic risk AUC (0.59 [95% CI: 0.51–0.67]) indicates modest discrimination by the Mavaddat PRS in this Singaporean cohort. Despite the combined model AUC (0.79 [95% CI: 0.74–0.84]) being lower than clinical risk alone, the combined model achieved higher sensitivity than any individual component (38.21% versus 12.20%, 4.07%, and 28.46% for clinical, polygenic, and monogenic risk, respectively). Across all three cohorts, sensitivity was consistently higher for the combined model than for any individual component, and positive NRI was observed in all cohorts relative to individual risk models (Table **3**), supporting the added value of integrating all three risk components.

Further investigation of the contribution of individual models to prediction of risk in the NCCS cohort showed that there was minimal overlap between individuals classified as elevated risk by different models (Figure **1**), indicating each model captures distinct subsets of risk. Of the individuals identified by only one risk model, 21.14% (26 of 123 cases) were identified due to monogenic risk from P/LP variants only, 7.32% (9 of 123 cases) were identified by clinical risk only, and 3.25% (4 of 123 cases) were identified by the polygenic risk model alone.

**Figure 1.**
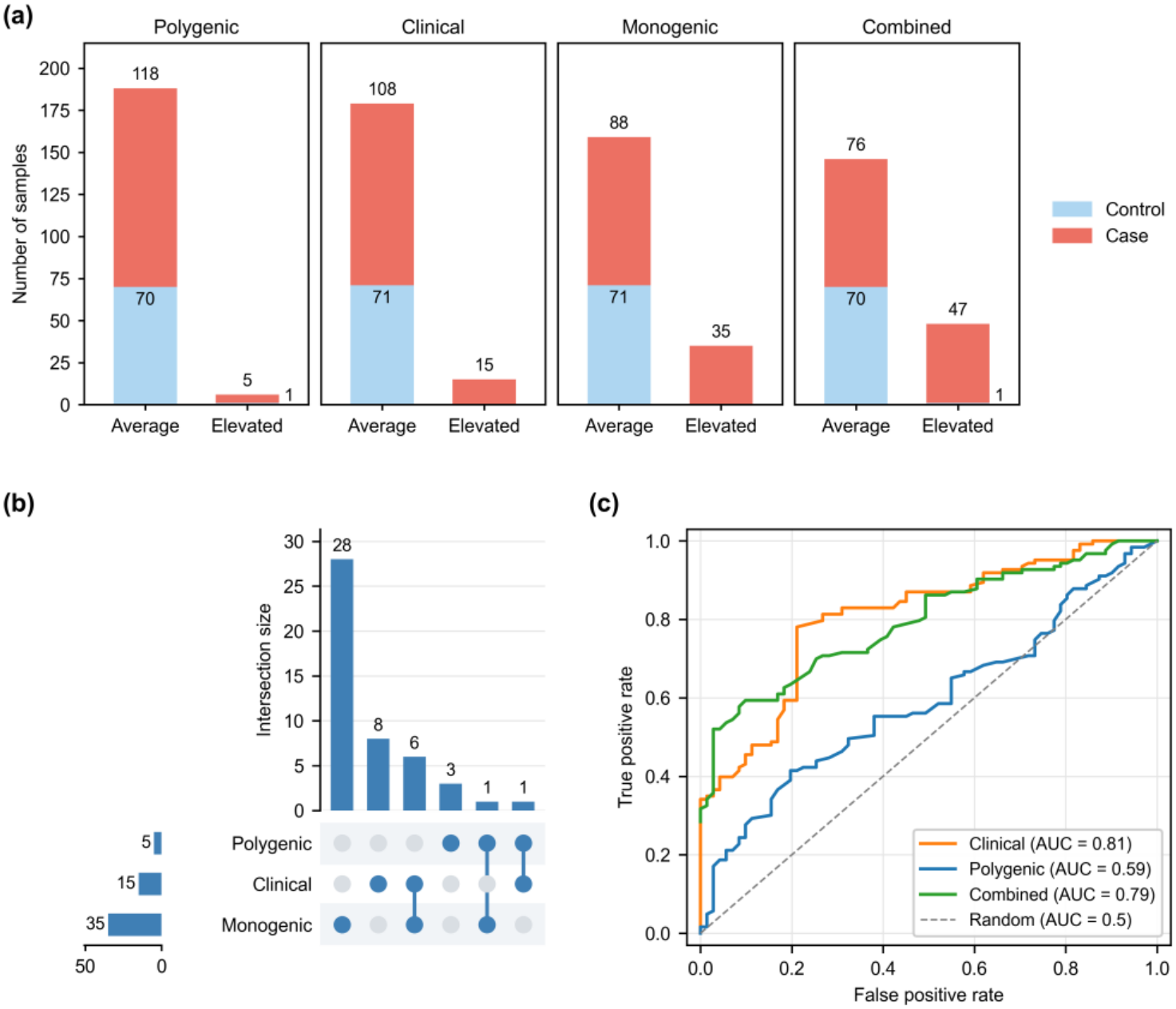
Contribution of different risk models to combined risk. Performance of individual and combined risk models in the NCCS cohort (n = 194). **(a)** Distribution of cases and controls classified as average or elevated risk by each risk component, shown for polygenic risk, clinical risk, monogenic risk, and combined risk. **(b)** Upset plot showing the number of cases identified as elevated risk by each combination of model components. Bars represent the count of cases identified exclusively or jointly by polygenic, clinical, and monogenic risk components. **(c)** Receiver operating characteristic (ROC) curves for polygenic risk (AUC=0.59), clinical risk (AUC=0.81), and combined risk (AUC=0.79) models. The diagonal dashed line represents random classification (AUC=0.5).

## 4. DISCUSSION

In this pilot study, we evaluated TAS-LRS and BGE as unified sequencing workflows for combined breast cancer risk stratification encompassing monogenic, polygenic, and clinical risk. Building on Nakamura et al.,^23^ who demonstrated that TAS-LRS off-target reads can generate PRS values concordant with short-read platforms across multiple cancer types, we extend this comparison to include BGE,^8^ evaluate risk classification concordance as the clinically relevant endpoint, and evaluate the combined risk model in European and Asian cohorts including a Singaporean cancer center population. Both platforms produced PRS classifications concordant with lcWGS (κ = 1.0 for all platform pairs), including TAS-LRS despite its different sequencing chemistry. In this small pilot cohort, these results provide preliminary support for TAS-LRS and BGE as alternatives to lcWGS for PRS-based risk stratification, larger studies are needed to confirm equivalence.

Benchmarking against the GIAB HG005 truth set confirmed that TAS-LRS achieves high imputation accuracy at PRS loci (mean non-reference concordance 97.6% across triplicates) despite off-target depths of only ∼1.2–3.5x, consistent with the established performance of GLIMPSE2 imputation with large reference panels.^10, 23^ Within-platform reproducibility was high for both TAS-LRS (mean pairwise R² 0.955) and lcWGS (mean pairwise R² 0.991), confirming that the modest accuracy difference between platforms is systematic rather than run-dependent. The differences in PRS locus callability and genotype concordance may be partly influenced by sequencing depth and coverage distribution across platforms. Although TAS-LRS achieved higher on-target sequencing depth than lcWGS, PRS genotyping using TAS-LRS also utilizes off-target reads, which may provide lower and less uniform coverage across genome-wide PRS loci.^23^ In contrast, lcWGS generates genome-wide sequencing data, potentially providing more consistent coverage for genotype imputation.^13^ This may explain the slightly lower callability observed for TAS-LRS compared with lcWGS and BGE. However, because TAS-LRS read depth was low at both concordant and discordant calls, depth alone did not distinguish discordant genotypes, and its contribution to discordance remains uncertain.

Beyond PRS, both BGE and TAS-LRS successfully detected pathogenic variants in the clinical samples, including variants missed by lcWGS at low sequencing depth, consistent with the known limitations of low-pass sequencing for rare variant detection.^5^ TAS-LRS has been reported to enable detection of structural variants, mobile element insertions, and epigenetic alterations beyond the reach of short-read platforms,^23^ although these capabilities were not assessed within the scope of this study due to the nature of the clinical samples used for validation. BGE’s higher off-target depth relative to lcWGS suggests potential for increased sample multiplexing;^8^ however, its exome-based panel design limits non-coding coverage, as evidenced by reduced depth at *BRCA1*:c.442-22_442-13del, located within an intron, and reliable intronic variant detection is dependent on panel design.

As proof-of-concept of clinical utility, applying the combined risk model to three case-control cohorts demonstrated consistently higher sensitivity for the combined model over any individual component, with positive NRI in all cohorts, consistent with prior studies demonstrating that integrating multiple risk components improves stratification.^1, 6, 21, 24–26^ Overlap analysis confirmed that each component identifies largely distinct subsets of at-risk individuals, demonstrating that no single component captures the full spectrum of breast cancer risk. The consistent performance of the combined model across European and Asian populations provides preliminary support for the applicability of the combined risk workflow to diverse Asian populations, consistent with prior reports.^1, 24^

This study has several limitations. The platform comparison was conducted in nine samples, sufficient for proof-of-concept but underpowered for formal equivalence claims. As such, larger studies are needed to confirm these findings. In addition, the NCCS cohort-level validation used lcWGS rather than TAS-LRS or BGE directly, justified by demonstrated platform concordance but representing an indirect validation at scale. Both UKB and NCCS cohorts used a case-control design, with cases defined by breast cancer diagnosis (ICD-10 code C50 for UKB; clinical diagnosis for NCCS) and controls restricted to individuals without personal or family history of breast cancer. Performance estimates from the NCCS cohort may therefore be optimistic relative to population-level screening settings. It is important to note that the NCCS cohort also carried a higher proportion of *BRCA1*, *BRCA2*, and *PALB2* pathogenic variants than the UKB subsets, which limits generalizability of the monogenic risk findings to population-based screening. Further, specificity of monogenic variant detection could not be formally assessed due to the small number of negative control samples (n = 2). Larger studies with systematic inclusion of negative controls are needed to characterize false positive rates across platforms.

In conclusion, TAS-LRS and BGE represent potentially viable unified workflows that warrant larger evaluation for combined breast cancer risk stratification, with the potential for lower cost than WGS. TAS-LRS may offer greater flexibility for structural variant detection and phasing, while BGE provides higher multiplexing potential. The consistent sensitivity advantage of the combined risk model across European and Asian populations,^1, 24^ with each component identifying distinct subsets of at-risk individuals, supports the feasibility of clinical translation of integrated risk stratification for personalized breast cancer screening and prevention.

## Author Contributions

**Kevin Nathanael Ramanto:** Conceptualization; Methodology; Software; Data curation; Investigation; Validation; Formal analysis; Visualization; Writing – original draft, Writing – review and editing. **Audrey Ng Qi Hui:** Investigation; Methodology. **Malini Sundar:** Investigation; Methodology. **Siao Ting Chong:** Project administration. **Bijak Rabbani:** Formal analysis. **Rayhan Maheswara Pramanda:** Formal analysis; Visualization; Writing – original draft. **Maureen Gembryani Mulia:** Writing – original draft; Writing – review and editing. **Laurensia Danis Anggradita:** Writing – review and editing. **Pamela Gan Hui Peng:** Conceptualization; Methodology; Software; Data curation; Investigation; Validation; Formal analysis; Visualization; Writing – original draft. **Arun George Devasia:** Formal analysis. **Alvin Wei Tian Ng:** Supervision; Formal analysis. **Mar Gonzalez-Porta:** Supervision; Formal analysis. **Levana Sani:** Conceptualization; Methodology; Software; Data curation; Investigation; Validation; Formal analysis; Visualization; Writing – original draft, Supervision. **Joanne Ngeow:** Conceptualization; Methodology; Software; Data curation; Investigation; Validation; Formal analysis; Visualization; Writing – original draft; Supervision; Resources.

## Acknowledgements

The authors would like to thank the clinical and research teams at the National Cancer Centre Singapore for their support with patient recruitment and sample collection. As well as Diagnostic Development (DxD) Hub for their guidance on the study design and for defining validation criteria used to assess the performance of the risk predictions.

## Data Availability Statement

UK Biobank data were accessed under application number 82910. HG005 sequencing data are available under accession EGAD50000001609. NCCS individual-level clinical and sequencing data are available from the corresponding author upon reasonable request and subject to institutional ethical approval.

## Ethics Statement

The study was approved by the SingHealth Centralized Institutional Review Board (CIRB), ECOS Ref: 2018-2456. All NCCS participants provided written informed consent. UK Biobank analyses were conducted under application 82910.

## Abbreviations

ACMG: American College of Medical Genetics and Genomics
AMP: Association for Molecular Pathology
AUC: area under the receiver operating characteristic curve
BGE: blended genome–exome sequencing
BOADICEA: Breast and Ovarian Analysis of Disease Incidence Estimation Algorithm
CAP: College of American Pathologists
CIRB: Centralized Institutional Review Board
CLIA: Clinical Laboratory Improvement Amendments
GIAB: Genome in a Bottle
GWAS: genome-wide association study
lcWGS: low-coverage whole-genome sequencing
LoA: limits of agreement
LoF: loss-of-function
MEC: Multiethnic Cohort
NCCS: National Cancer Centre Singapore
NRI: net reclassification improvement
P/LP: pathogenic/likely pathogenic
PRS: polygenic risk score
TAS-LRS: targeted adaptive sampling long-read sequencing
UKB: UK Biobank
VUS: variant of uncertain significance
WES: whole-exome sequencing
WGS: whole-genome sequencing
1KGP: 1000 Genome Project

## SUPPLEMENTARY DATA

**Figure S1.**
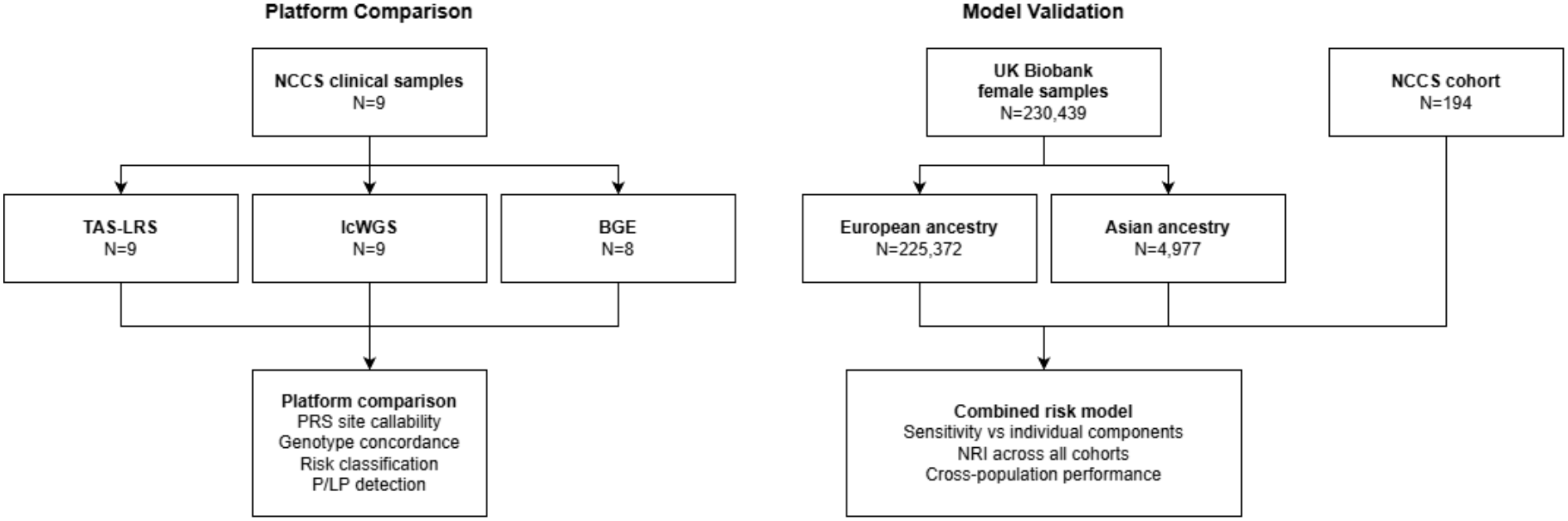
Study design overview. The study comprised two parallel arms. The platform comparison study evaluated three sequencing platforms (TAS-LRS, lcWGS, and BGE) in nine NCCS clinical samples, assessing PRS-site callability, genotype dosage concordance, categorical risk classification concordance, and detection of known P/LP variants in *BRCA1, BRCA2*, and *PALB2*. Eight of nine samples were sequenced by BGE due to the 8-plex run design constraint. The model validation study applied the combined risk model to UKB European-ancestry (n = 225,372) and Asian-ancestry (n = 4,977) population-based samples, and to a Singaporean clinical cohort from the National Cancer Centre Singapore (NCCS; n = 194 after QC filtering and control selection).

**Figure S2.**
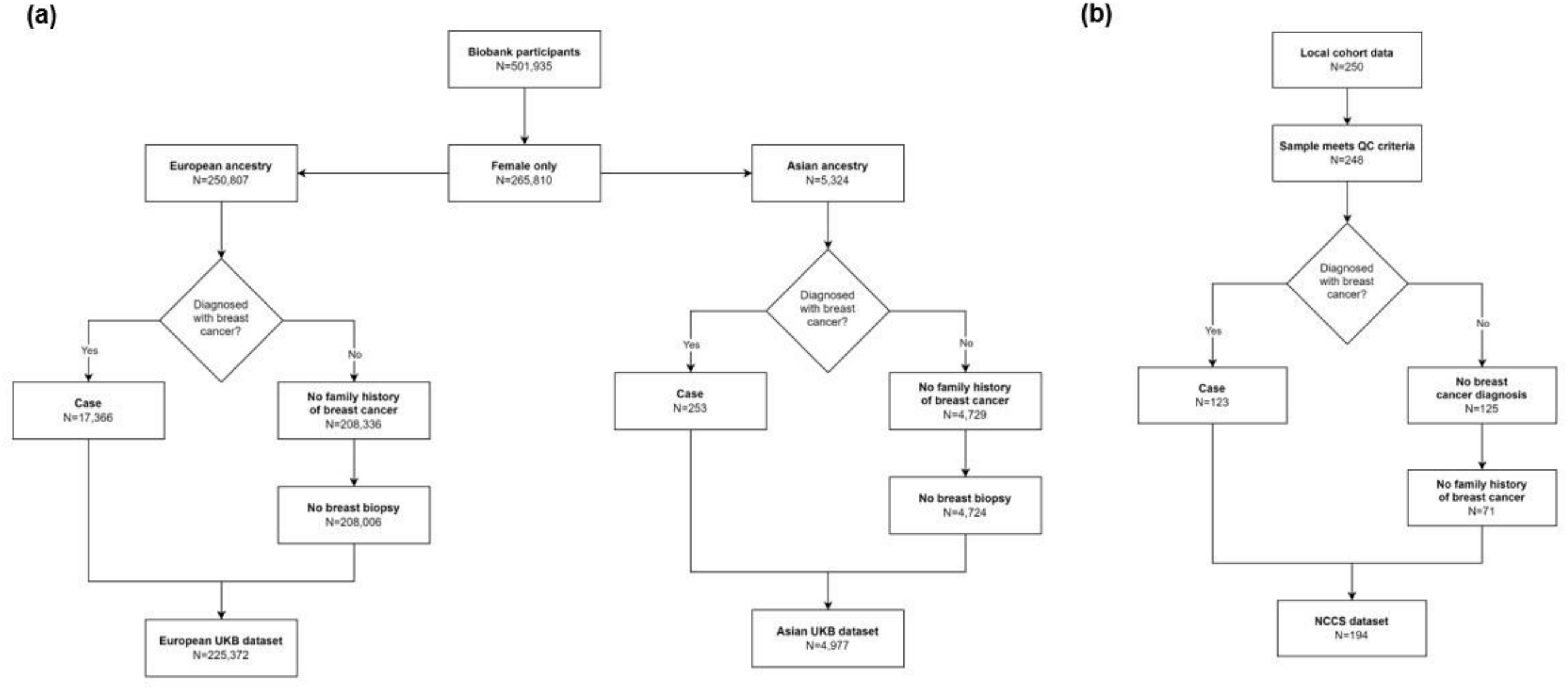
Selection of study participants. **(a)** UK Biobank: from 501,935 participants, 265,810 females were selected and split by genetic ancestry. Cases were women diagnosed with breast cancer, and controls were women with no family history of breast cancer and no breast biopsy. This gave a European-ancestry dataset of 225,372 (17,366 cases; 208,006 controls) and an Asian-ancestry dataset of 4,977 (253 cases; 4,724 controls). **(b)** NCCS local cohort: 250 samples, 248 passed QC. Cases were women diagnosed with breast cancer (n = 123), and controls were women without breast cancer and with no family history (n = 71), giving a final dataset of 194.

**Figure S3.**
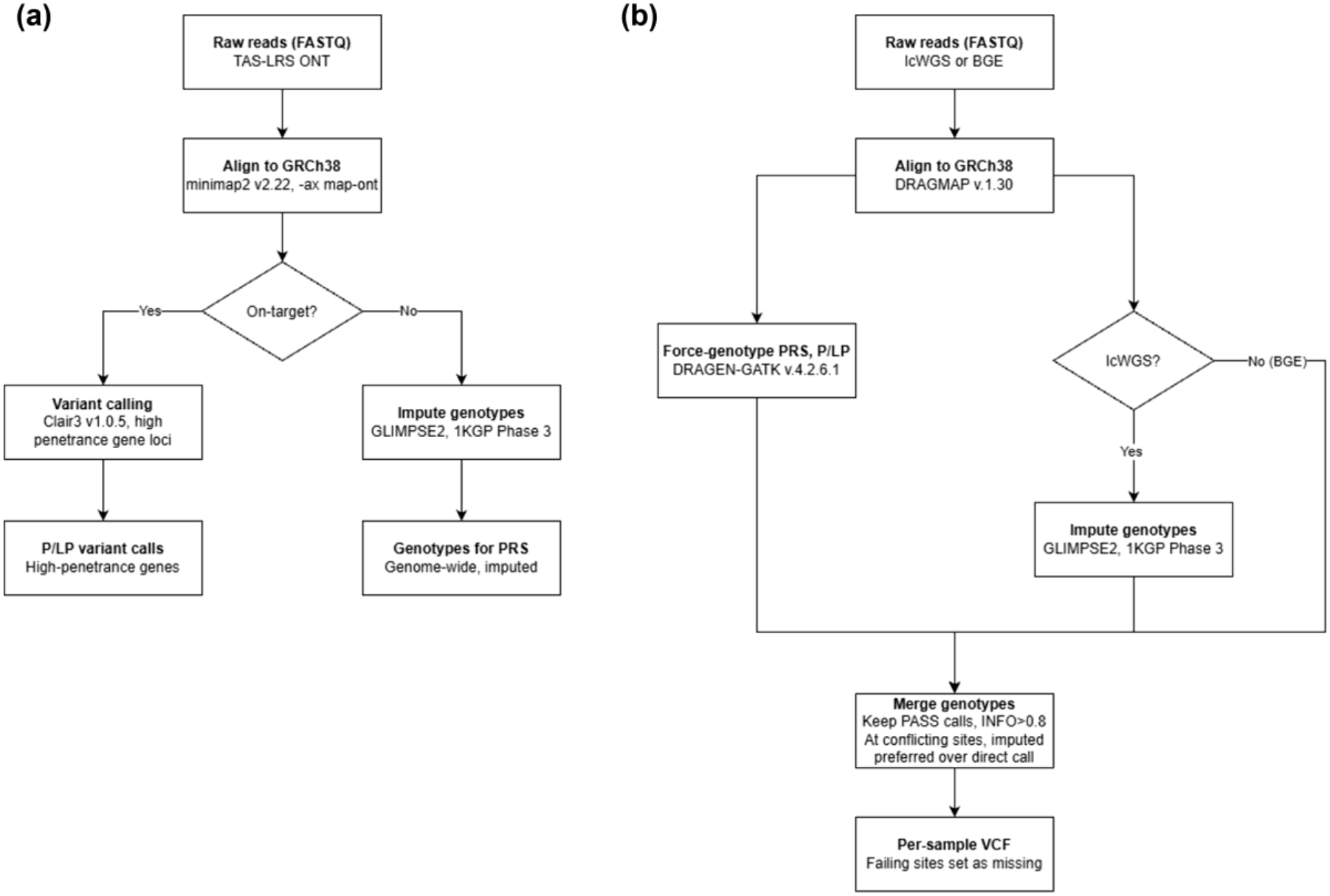
Bioinformatics workflows for variant calling and PRS genotyping. **(a)** TAS-LRS: Nanopore reads were aligned to GRCh38 using minimap2. On-target reads were used to call pathogenic or likely pathogenic (P/LP) variants in high-penetrance genes using Clair3, while off-target reads were imputed using GLIMPSE2 with the 1KGP Phase 3 reference panel to obtain genome-wide genotypes for PRS calculation. **(b)** lcWGS and BGE: Reads were aligned to GRCh38 using DRAGMAP, and PRS-associated and P/LP sites were force-genotyped using GATK-DRAGEN. lcWGS data were additionally imputed using GLIMPSE2. Called and imputed genotypes were then merged into a single VCF file per sample, retaining PASS calls and imputed sites with INFO scores > 0.8. At sites with conflicting genotype calls, the imputed genotype was prioritized, while sites failing the filtering criteria were set to missing.

**Table S1.**
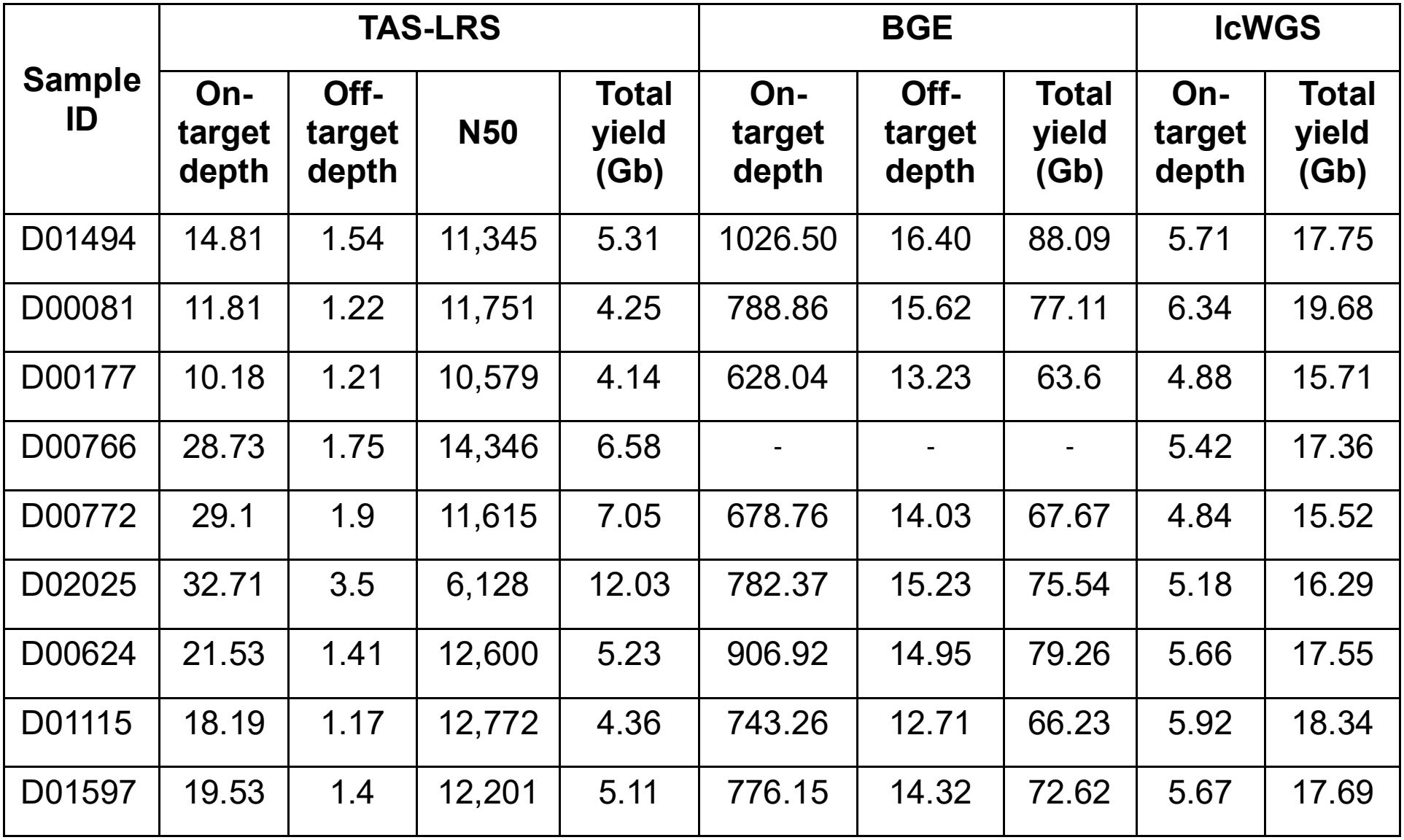
Sequencing metrics by platform. On-target and off-target depth, N50 (TAS-LRS) and total yield for each sample. TAS-LRS reached 10.2-32.7× on-target depth, but off-target depth was only 1.2-3.5×, about 8-16-fold lower. TAS-LRS read N50 ranged from 6,128 to 14,346 bp. BGE had the highest on-target depth (628-1,027×) with 12.7-16.4× off-target depth. lcWGS gave on-target depth of 4.8-6.3×.

**Table S2.**
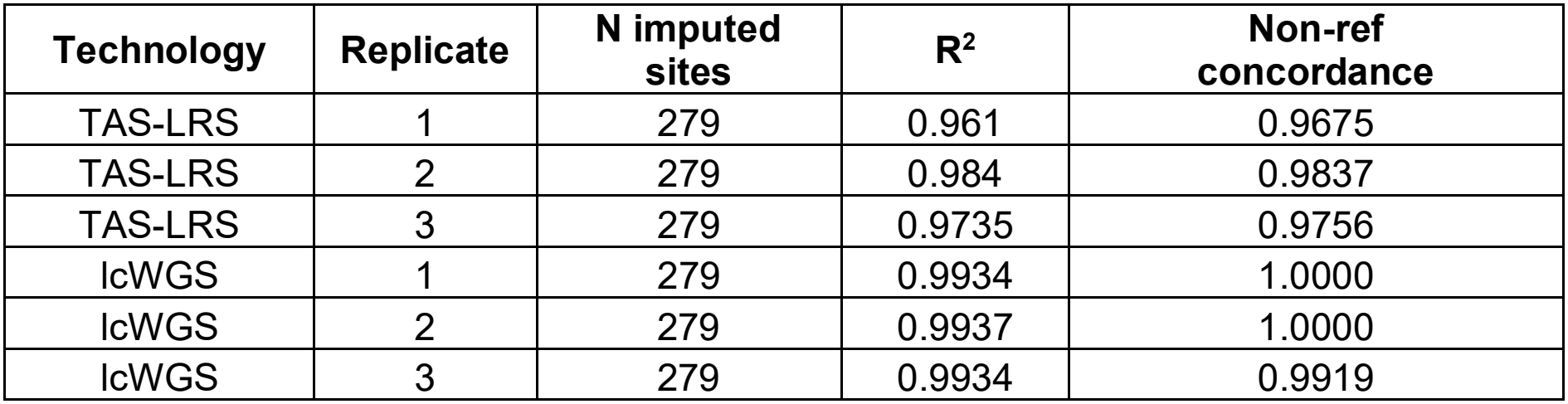
Imputation accuracy of TAS-LRS and lcWGS against the GIAB HG005 truth set. Genotype imputation was performed across 279 benchmarking sites for three independent replicates of each platform. lcWGS was more accurate (R² 0.993–0.994; non-reference concordance 0.992–1.000) than TAS-LRS (R² 0.961–0.984; non-reference concordance 0.968–0.984), consistent with the lower and less uniform off-target coverage of TAS-LRS.

| **Technology** | **Replicate** | **N imputed sites** | **R<sup>2</sup>** | **Non-ref concordance** |
|---|---|---|---|---|
| TAS-LRS | 1 | 279 | 0.961 | 0.9675 |
| TAS-LRS | 2 | 279 | 0.984 | 0.9837 |
| TAS-LRS | 3 | 279 | 0.9735 | 0.9756 |
| lcWGS | 1 | 279 | 0.9934 | 1.0000 |
| lcWGS | 2 | 279 | 0.9937 | 1.0000 |
| lcWGS | 3 | 279 | 0.9934 | 0.9919 |

**Table S3.** Within-platform reproducibility of imputed dosage scores across technical replicates. Pairwise R² between replicate runs within each platform. Both platforms were highly reproducible. lcWGS was more consistent (mean R² = 0.991, SD = 0.006) than TAS-LRS (mean R² = 0.955, SD = 0.007).

| **Platform** | **Comparison** | **R<sup>2</sup>** | **Mean within-platform** |
|---|---|---|---|
| TAS-LRS | Rep 1 vs Rep 2 | 0.9510 | 0.9551 (SD = 0.0067) |
| TAS-LRS | Rep 1 vs Rep 3 | 0.9498 |  |
| TAS-LRS | Rep 2 vs Rep 3 | 0.9646 |  |
| lcWGS | Rep 1 vs Rep 2 | 0.9994 | 0.9912 (SD = 0.0058) |
| lcWGS | Rep 1 vs Rep 3 | 0.9869 |  |
| lcWGS | Rep 2 vs Rep 3 | 0.9873 |  |

