## Supplementary Methods for "Toward single-assay genomic profiling for combined breast cancer risk stratification"

*Corresponding author: Joanne Ngeow (joanne.ngeow@ntu.edu.sg)

### Low coverage Whole Genome Sequencing (lcWGS)

#### Sample Collection and DNA Extraction

A total of 250 whole blood samples were recruited from the Cancer Genetics Service at the National Cancer Centre Singapore (NCCS). Genomic DNA (gDNA) was extracted using the Qiagen Blood & Cell Culture DNA Midi Kit. Quality control (QC) assessments of the extracted gDNA were performed using a NanoDrop spectrophotometer and Qubit Fluorometer with the dsDNA HS Assay Kit (Thermo Fisher Scientific). The extracted gDNA yielded an average concentration of 47.68 ng/µL, with an average purity ratio of 1.86 for A260/A280 and 2.33 for A260/A230.

#### Library Preparation

Semi-automated library preparation was performed on the MGISP-100 DNA Sequencing Library Preparation System according to the manufacturer’s protocol. 400 ng of extracted gDNA per sample were enzymatically fragmented, barcoded, and amplified using the MGIEasy FS DNA Library Prep Set and QC was conducted using the Qubit dsDNA HS Assay Kit (Thermo Fisher Scientific) and Agilent TapeStation system with High Sensitivity D1000 ScreenTape (Agilent). The average double-stranded library product had a concentration of 53.94 ng/µL (5.89 pmol) and an average fragment size of 416.52 bp.

#### Library Pooling and Circularization

Double-stranded libraries were normalized and grouped into four pools of eight libraries, with two pools each containing one sequencing control library. These pools were circularized on the MGI SP-100 instrument. The concentration of single-stranded circularized libraries was assessed using the Qubit ssDNA Assay Kit (Thermo Fisher Scientific). The average yield of single-stranded circularized library pools obtained was 1.35 ng/µL (9.8 fmol/µL).

#### DNB Generation

DNA nanoball (DNB) generation was performed manually using the CFX instrument (Biorad), with each circularized library pool converted into one DNB pool. The average yield of DNB pools was 16.88 ng/µL, as measured by the Qubit ssDNA assay (Thermo Fisher Scientific).

#### Sequencing

Sequencing was conducted on the MGI DNBSEQ-G400 platform using the MGI DNBSEQ-G400RS High-Throughput Sequencing Set (FCL PE150), according to the manufacturer’s protocol. DNB pools were manually loaded into individual lanes of an FCL PE150 flow cell using the MGIDL-200H loader. Each flow cell lane yielded an average of 458.4 million reads, with an average Q30 score of 92.3%. Across all samples, the average sequencing output per sample was 57.25 million reads, with an average Q30 score of 92.28%.

### Blended Genome-Exome Sequencing (BGE)

#### *Optimization*

5 Hapmap samples (Coriell) and 3 replicates of HG005 (GIAB) were prepared using the Blended Genome Exome (BGE) technology. Library preparation for both Whole Genome Sequencing (WGS) and Whole Exome Sequencing (WES) components was performed using TWIST Bioscience technology according to the manufacturer’s protocol. Both WGS and WES libraries were then converted for sequencing on the MGI technology according to the manufacturer’s protocol, with a target of 5X depth coverage for WGS (off-target signal) and 30X depth coverage for WES (on-target signal).

##### Whole Genome Sequencing (WGS) Library Preparation

For WGS library construction, 50 ng of genomic DNA per sample was processed using the Twist Library Preparation EF Kit 2.0. This protocol includes enzymatic fragmentation, end repair, and A-tailing. Adapter ligation, barcoding, and amplification were subsequently performed using the Twist Universal Adapter System - TruSeq Compatible. Library quality and concentration were assessed using the Qubit dsDNA High Sensitivity Assay (Thermo Fisher Scientific) and the Agilent TapeStation with High Sensitivity D1000 ScreenTape (Agilent). The average yield of the WGS libraries was 145.28 ng/µL, with an average fragment size of 300.5bp.

##### Whole Exome Sequencing (WES) Library Preparation

Eight individual WGS libraries were pooled together manually, each contributing 187.5 ng, and then concentrated. Two replicate pools were generated, and hybridization, target capture, and post-capture amplification were performed using the Twist Alliance Clinical Research Exome panel in combination with Twist Universal Blockers, the Twist Standard Hybridization and Wash Kit v2, and Twist Dry Down Beads. Hybridization was carried out for up to 20 hours before enrichment. One replicate pool (ILLMN) was amplified according to the manufacturer’s protocol, and the other replicate pool (MGI) was amplified directly with the MGI APP-A Primer. Quality control was conducted using the Qubit dsDNA High Sensitivity Assay and the Agilent TapeStation HSD1000. The resulting WES library pools had a final average yield of 19.9 ng/µL (3 pmol) and an average fragment size of 302 bp.

##### Library Conversion for MGI Sequencing (App-A)

The WGS libraries and ILLMN-WES library pool were prepared for MGI sequencing using the MGIEasy Universal Library Conversion Kit (App-A). For each conversion, 50 ng of WGS or WES library input was used. The conversion was performed using the MGI SP-100 instrument. Post-conversion quality control was performed using the Qubit dsDNA High Sensitivity Assay. The average yield for WGS App-A converted libraries was 22.89 ng/µL (3.46 pmol), while the average yield for the WES App-A ILLMN library pool was 33.8 ng/µL (5.09 pmol).

##### Library Pooling Circularization

Following conversion, the WGS App-A circularization pools were normalized and manually pooled together. A total of three pools, one pool containing eight App-A WGS libraries, one pool containing one App-A ILLMN WES library pool and the last pool containing one MGI WES Library pool, were then circularized using the MGIEasy Universal Library Conversion Kit (App-A) on the MGI SP-100 instrument. App-A Circularized libraries were quantified using the Qubit single-stranded DNA assay, yielding an average concentration of 1.86 ng/µL (250.67 fmol/µL) per pool.

##### Library Pooling and DNB Generation

To achieve the target depth coverage of both WGS & WES signals, the App-A circularized pools were combined in a 1:4 ratio and processed for manual DNA nanoball (DNB) generation using the CFX96 Touch Real-Time PCR Detection System. A total of two DNB pools were generated; one pool containing the App-A WGS circularized pool and App-A ILLMN WES (DNB Pool 1); one pool containing the App-A WGS circularized pool and MGI WES circularized pool (DNB Pool 2). Quality control of DNBs was performed using the Qubit single-stranded DNA assay, and the average DNB pool yield was 43.25 ng/µL. DNB pools exceeding 40ng/uL were diluted to 40ng/uL for sequencing.

##### Sequencing

Sequencing was carried out on the MGI DNBSEQ-G400 platform using the DNBSEQ-G400RS High Throughput Sequencing Set (App-A FCL PE150). The DNB pools were manually loaded into a single lane of the FCL PE150 flow cell using the MGIDL-200H, DNB Pool 1 was loaded into lanes 1 & 2, and DNB Pool 2 was loaded into lanes 3 & 4. App-A Sequencing generated an average of 467.04 million reads per lane, with a mean Q30 score of 94.76%. The data generated from lane 1 and 2 (ILLMN) were then merged and compared to the data generated from lane 3 & 4 (MGI). The data from all 4 lanes were subsequently merged for downstream analysis.

#### *Clinical Samples*

A subset of 8 out of 250 samples processed for lcWGS, was also processed for BGE following the same WGS & WES ratios according to the manufacturer’s protocol. The average WGS library yield was 117.25 ng/µL, with an average fragment size of 379.63 bp. The resulting WES library pool had a concentration of 30.4 ng/µL (3.64 pmol) and a fragment size of 380 bp. The average concentration of the WGS App-A converted libraries and the WES App-A library pool were 42.73 ng/µL (5.16 pmol), 33.6 ng/µL (4.02 pmol) respectively. The subsequent APP-A circularized library pool had a concentration of 2.47 ng/µL (263.88 fmol/µL) and a DNB pool concentration of 62.5 ng/µL. The single DNB pool was then loaded into all 4 lanes of the PE150 FCL flow cell. Sequencing results showed an average yield of 491.77 million reads per lane, with an average Q30 quality score of 95.21%.

#### Targeted Adaptive Sampling–Long Read Sequencing (TAS-LRS)

A total of 9 out of 250 samples processed for low-coverage whole genome sequencing (lcWGS) was further analyzed using Targeted Adaptive Sampling–Long Read Sequencing (TAS-LRS) on the Oxford Nanopore Technologies (ONT) platform.

##### Genomic DNA Shearing and Quality Control

To optimize the fragment size for adaptive sampling, genomic DNA was sheared using an alternative shearing method to achieve an average fragment length of approximately 24 kilobase pairs (kbp), with the goal of attaining an on-target N50 fragment size of 10 kbp. Quality control of the sheared DNA was conducted using the Qubit dsDNA High Sensitivity Assay (Thermo Fisher Scientific) and the Agilent TapeStation system with High Sensitivity D1000 ScreenTape to assess both DNA concentration and fragment size distribution.

##### Library Preparation

Library preparation was initiated with 1,000 ng of sheared genomic DNA per sample. End-repair, native barcoding, and adapter ligation were performed using a combination of New England BioLabs NEBNext Companion Module for Oxford Nanopore Technologies (ONT) Ligation, NEBNext Quick Ligation Reaction Buffer, and NEB Blunt/TA Ligase Master Mix. Barcoding was carried out using the ONT Native Barcoding Kit 24 V14 and the ONT Native Barcoding Auxiliary Kit V14. After barcoding, three individually barcoded samples were pooled into a single sequencing-ready library. The final pooled library was quantified using the Qubit dsDNA High Sensitivity Assay, with an average yield of 25.47 ng/µL (47.6 fmol).

##### Sequencing on ONT P2 Solo

Sequencing was performed on the Oxford Nanopore Technologies P2 Solo platform using a PromethION Flow Cell (R10.4.1). The library pool was divided and loaded onto the flow cell in three stages in accordance with the manufacturer’s recommendations. At the beginning of the run, the first portion of the library was loaded. Between 20 and 24 hours of sequencing, a nuclease wash was performed using the ONT Flow Cell Wash Kit XL, after which the second portion of the library was loaded. A final nuclease wash was conducted between 40 and 48 hours of sequencing, during which the remaining library was retrieved from the flow cell, washed, and reloaded for additional sequencing.

During the first hour of the sequencing run, whole genome sequencing was performed using high-accuracy (HAC) live basecalling mode. This was followed by a 72-hour adaptive sampling phase using the FAST basecalling mode. During this phase, the live alignment functionality was not enabled. The sequencing process utilized a combination of ONT reagents, including the ONT Native Barcoding Kit 24 V14, ONT Sequencing Auxiliary Vials V14, and the ONT Flow Cell Wash Kit XL.

Three of the nine samples were sequenced using MinKNOW version 24.02.16, resulting in a total output yield of 18.71 gigabases (Gb). These samples achieved an average on-target mean depth of 12× per sample, with an average off-target mean depth of 1.32×. The average on-target N50 read length per sample was 11.23 kbp, and the average enrichment ratio was 9.11. The remaining six samples were sequenced using MinKNOW version 24.11.10, which produced an average total output yield of 27.92 Gb per sample. These runs resulted in an average on-target mean depth of 25×, an average off-target mean depth of 1.9×, an average on-target N50 of 11.61 kbp, and an average enrichment ratio of 14. The average number of sequencing pores available per flow cell was 5,082 pores per flow cell.
